# Adiposity and blood pressure across Asian body mass index cut-offs: a North to South gradient among 19,391 Vietnamese adults

**DOI:** 10.64898/2026.12.22.26371210

**Authors:** Nhan Thi Ho, Cuong Tat Do

**Author notes:** **Corresponding author:** Nhan Thi Ho, Research Management Department, Vinmec International Hospital, Hanoi, Vietnam. Cuong Tat Do, Vinmec International Hospital, Hanoi, Vietnam.

## Abstract

Asian populations develop hypertension at a lower body mass index (BMI) than European populations, which led to lower Asian BMI cut-offs. Whether one national cut-off suits a country as long as Vietnam is unknown. We analysed screening data from 19,391 adults (11,666 from 11 northern sites and 7,725 from 6 southern Mekong Delta sites) enrolled in the ARCT-154 COVID-19 vaccine trial in 2021. Among 17,729 adults not taking antihypertensive drugs, we estimated the association of BMI with blood pressure (BP) across the BP distribution using quantile regression with a cluster bootstrap, linear quantile mixed models and generalised additive models with site random effects. We also estimated prevalence ratios, population attributable fractions by g-computation and a decomposition of the regional BP gap. On Asian cut-offs, 52.9% of southern and 38.6% of northern adults had a BMI of 23 kg/m² or more, against 30.3% and 16.2% at 25 kg/m². The southern excess grew from 0.35 kg/m² at the 10th BMI percentile to 2.01 kg/m² at the 90th. Each 1 kg/m² of BMI was associated with 1.06 mmHg (95% CI 0.97 to 1.16) higher systolic BP in the South and 0.76 mmHg (0.56 to 0.97) in the North, a difference of 0.30 mmHg (0.07 to 0.54) that held at the median and upper quantiles. The northern curve flattened above 25 kg/m² while the southern curve stayed close to linear. Prevalence ratios for raised BP at a BMI of 30 kg/m² or more were 2.96 (2.42 to 3.60) in the South and 1.76 (1.04 to 2.96) in the North. Moving everyone with a BMI of 23 kg/m² or more to 18.5–22.9 kg/m² would remove 27.7% of raised BP in the South and 11.5% in the North, about twice the share captured by the international cut-off of 25 kg/m². The younger age of southern adults masked the BP cost of their extra adiposity. Adiposity and its BP cost rise from North to South Vietnam, and the Asian cut-off of 23 kg/m² captures most of the preventable burden.

## Introduction

Raised blood pressure (BP) is the leading modifiable cause of cardiovascular death worldwide, and the number of adults with hypertension has roughly doubled since 1990, with most of the growth in low- and middle-income countries [1]. Over the same period, obesity has risen in almost every country [2]. Excess adiposity is one of the strongest drivers of essential hypertension. It raises BP through renal sodium retention, activation of the renin-angiotensin-aldosterone system and sympathetic overactivity [3].

Asian adults carry more body fat at a given body mass index (BMI) than adults of European origin, and they show cardiometabolic risk at lower BMI levels [4,5]. The World Health Organization (WHO) Regional Office for the Western Pacific therefore proposed in 2000 that overweight in Asian adults should start at 23 kg/m² and obesity at 25 kg/m² [6], instead of the international cut-offs of 25 and 30 kg/m² [7]. A WHO expert consultation later kept the international categories but added public health action points at 23, 27.5, 32.5 and 37.5 kg/m², noting that the right cut-off differs between Asian populations [5]. A direct comparison of Chinese, Indonesian and Vietnamese adults found that the BMI to hypertension relationship differs between East and Southeast Asians and suggested that country-specific cut-offs might be needed [8].

Vietnam is going through a fast nutrition transition. The national prevalence of overweight roughly doubled between 2000 and 2005 [9], and by 2020 about one in five adults aged 25 to 64 years was overweight or obese on international cut-offs while 28.3% had hypertension [10,11]. Fewer than one in three adults with hypertension were treated in the last national hypertension survey [12]. The country stretches over 1,600 km from the Red River Delta in the North to the Mekong Delta in the South, and the two regions differ in climate, diet, livelihoods and health services. Surveys in the Mekong Delta and pooled national data describe high and rising levels of adiposity and BP [13,14], but national estimates can hide regional gradients, and no study has asked whether the BMI to BP relationship itself differs between the North and the South.

Most studies of BMI and BP model the mean BP or the odds of hypertension. These approaches assume that BMI shifts every part of the BP distribution by the same amount. Quantile regression relaxes that assumption and shows whether adiposity matters more for people already in the upper tail of BP [15,16]. This matters for prevention, because a modest shift of the whole distribution can prevent more disease than targeting the people at the top [17].

The ARCT-154 vaccine trial screened about 19,000 adults at 17 sites in northern and southern Vietnam in 2021 and measured weight, height and BP with the same protocol at every site [18]. Using these screening data, we aimed to (1) describe adiposity by region on Asian and international BMI cut-offs, (2) estimate the association of BMI with systolic BP (SBP) and diastolic BP (DBP) across the BP distribution and compare it between regions, (3) estimate the share of raised BP attributable to BMI at or above the Asian and the international cut-offs, and (4) decompose the regional BP and BMI gaps into the parts explained by age, sex, smoking and BMI.

## Methods

### Study design, setting and participants

This is a cross-sectional secondary analysis of screening data from the ARCT-154 trial (ClinicalTrials.gov NCT05012943), an observer-blind, randomised, placebo-controlled trial of a self-amplifying mRNA COVID-19 vaccine in Vietnamese adults aged 18 years or older [18]. Participants were recruited at 17 study sites in seven provinces. Phase 1 data was not included in this secondary analysis because Phase 1 only recruited 100 healthy participants. Phase 2, 3a, 3b, 3c were included in this secondary analysis. Participants were recruited for Phase 2 from 18/09/2021 to 28/09/2021, Phase 3a from 24/09/2021 to 29/09/2021, Phase 3b from 11/10/2021 to 29/10/2021 and Phase 3c from 01/11/2021 to 08/11/2021. The trial was completed on 18/01/2023.

We grouped the sites into two regions. The North comprised 11 sites in Hanoi, Bac Ninh, Hung Yen and Thanh Hoa provinces, and the South comprised 6 sites in Vinh Long, Tien Giang and Dong Thap provinces in the Mekong Delta. The trial enrolled healthy adults and adults with stable chronic conditions. We included all randomised participants from phases 2, 3a, 3b and 3c and excluded the 100 healthy participants of phase 1. We followed the STROBE guideline for cross-sectional studies [19] (S1 Checklist).

### Measurements

Trained study staff measured weight, height, SBP, DBP, heart rate and body temperature at the screening visit according to the trial protocol. Medical history and concomitant medications were recorded at screening and coded. We defined known hypertension as a recorded history of hypertension or use of antihypertensive medication, and diabetes as a recorded history or a ticked item in the screening checklist. Smoking was recorded as current or former smoking versus never or not reported. We excluded biologically implausible values (weight outside 30 to 200 kg, height outside 120 to 210 cm, BMI outside 12 to 60 kg/m², SBP outside 70 to 260 mmHg, DBP outside 40 to 150 mmHg, or DBP not lower than SBP).

### Definitions

BMI was weight in kilograms divided by height in metres squared. We classified BMI on the Asian cut-offs of the WHO Western Pacific Region (underweight below 18.5, normal 18.5 to 22.9, overweight 23.0 to 24.9, obese I 25.0 to 29.9 and obese II 30.0 kg/m² or more) [6] and on the international WHO cut-offs (underweight below 18.5, normal 18.5 to 24.9, overweight 25.0 to 29.9 and obese 30.0 kg/m² or more) [7]. Raised BP was a screening SBP of 140 mmHg or more or a DBP of 90 mmHg or more [20]. Hypertension was raised BP or known hypertension.

### Statistical analysis

The primary analysis sample was adults not taking antihypertensive medication, because treatment lowers BP and would weaken the BMI to BP association [21]. All BP models adjusted for age (natural cubic spline with 3 degrees of freedom), sex and smoking, and models that pooled the regions also adjusted for region. BMI was centred at 23 kg/m².

We reported the prevalence of each BMI category by region and sex, crude and directly standardised for age and sex to the WHO world standard population [22]. To describe how the regional BMI difference varied across the BMI distribution, we fitted quantile regressions of BMI on region at the 10th, 25th, 50th, 75th and 90th percentiles.

We fitted quantile regressions of SBP and DBP at the same five quantiles [15] with the Frisch-Newton algorithm. Models estimated a common BMI slope, region-specific slopes, region and sex-specific slopes, differences by BMI category, and natural spline curves of BMI with knots at 20, 23, 25 and 27.5 kg/m². Confidence intervals came from the wild gradient bootstrap clustered by site [23], which remains valid with few clusters of unequal size. We tested whether the BMI slope was equal across the five quantiles with a Wald test. Mean associations came from ordinary least squares with site-clustered standard errors. As a check on clustering, we fitted linear quantile mixed models with a site random intercept [24], with confidence intervals from a site-block bootstrap.

To describe the shape of the BMI to BP curves, we fitted generalised additive models (GAM) with region-specific penalised smooths of BMI, sex-specific smooths of age, region by sex terms, smoking and a site random effect, estimated by fast restricted maximum likelihood with discretised covariates [25]. A difference smooth (an ordered factor for the South) tested whether the shape differed between regions, and a maximum likelihood comparison with a linear BMI term tested non-linearity. Outcomes were SBP, DBP, pulse pressure, heart rate and raised BP (logit link). We predicted regional differences at fixed BMI values for a non-smoking adult aged 45 years, averaged over sex.

We estimated prevalence ratios (PR) of raised BP by BMI category with modified Poisson regression and site-clustered robust standard errors [26], and tested the interaction between BMI and region. Population attributable fractions (PAF) were estimated by g-computation from a logistic model with region-specific BMI category effects. Each scenario compared the observed prevalence with the predicted prevalence after moving everyone in one or more BMI categories to a reference category. The main scenarios moved everyone with a BMI of 23 kg/m² or more to 18.5 to 22.9 kg/m² (the Asian cut-off) and moved everyone with a BMI of 25 kg/m² or more to 23.0 to 24.9 kg/m² (the excess captured by the international cut-off alone). We repeated the PAF analysis for hypertension in all adults.

We decomposed the South minus North gap in mean SBP, DBP and BMI, and in their 10th to 90th percentiles, using recentred influence function (RIF) regression [27]. The RIF of each statistic was regressed on age, sex, smoking and BMI (linear and quadratic terms, for the BP outcomes) in the pooled sample with a South indicator. The part explained by each covariate group was the regional difference in covariate means multiplied by the pooled coefficients, and the remainder was the unexplained part.

We identified the BMI cut-off that best separated adults with and without raised BP by maximising the Youden index [28] and reported the area under the receiver operating characteristic curve (AUC). For PAF, decomposition and cut-off estimates, the primary 95% confidence intervals came from 500 bootstrap samples that resampled participants within each site. Because only six southern sites were available, we also report a conservative interval that resampled whole sites within each region.

Between-site variation was described with linear mixed models with uncorrelated random intercepts and random BMI slopes by site. We reported the intraclass correlation (ICC), tested the random slope with a likelihood ratio test, and estimated the share of between-site variance in BMI explained by region.

Sensitivity analyses repeated the main slope models (1) in all adults with 15 mmHg added to SBP and 10 mmHg added to DBP of treated adults [21], (2) in all adults with observed BP, (3) excluding known hypertension, (4) using the mean of the screening BP and the BP at the first visit at least 7 days later, (5) excluding participants with fever (37.5 °C or more) at screening, (6) after dithering BP values ending in 0 or 5, (7) excluding sites where more than 25% of SBP readings ended in 0, (8) excluding phase 3c, (9) additionally adjusting for diabetes and heart rate, (10) excluding underweight adults and (11) replacing region with site fixed effects. We also described terminal digit preference for BP and rounding of weight and height by site.

Analyses used R version 4.5.1 [29] with the quantreg, lqmm, mgcv, lme4 and sandwich packages. Bootstraps ran in parallel with fixed seeds. Tests were two-sided at the 5% level.

### Ethics statement

The trial protocol was approved by the ethics committee of the Vietnam National Ethics Committee in Biomedical Research of the Ministry of Health (approval number 110/CN-HDDD). All participants gave written informed consent before screening. This secondary analysis used de-identified trial data.

## Results

### Participants

Of 19,494 randomised participants, 19,391 had valid screening measurements after excluding the 100 phase 1 participants and 3 with implausible BP or BMI (S1 Appendix, Table S1). The North contributed 11,666 adults and the South 7,725 (Table 1). Southern adults were younger (mean age 44.5 versus 48.6 years) and fewer reported current or former smoking (24.9% versus 37.1%). Known hypertension was almost three times as common in the South (16.9% versus 5.9%), and 14.4% of southern adults were taking antihypertensive drugs compared with 4.7% in the North. Mean SBP was the same in both regions (129.2 and 129.3 mmHg) and raised BP was similar (24.1% and 22.9%). Mean heart rate was 5.4 beats per minute higher in the South. After excluding 1,662 treated adults, the primary sample comprised 17,729 adults (11,117 in the North and 6,612 in the South).

**Table 1.** Characteristics of participants at screening by region.

| **Characteristic** | **Overall** | **North** | **South** |
|---|---|---|---|
| **N** | **19,391** | **11,666** | **7,725** |
| Age, years, mean (SD) | 47.0 (13.2) | 48.6 (13.3) | 44.5 (12.7) |
| Age group |  |  |  |
| 18–29 | 2162 (11.1) | 1170 (10.0) | 992 (12.8) |
| 30–39 | 3583 (18.5) | 1796 (15.4) | 1787 (23.1) |
| 40–49 | 4641 (23.9) | 2517 (21.6) | 2124 (27.5) |
| 50–59 | 5440 (28.1) | 3574 (30.6) | 1866 (24.2) |
| 60–69 | 3043 (15.7) | 2226 (19.1) | 817 (10.6) |
| 70+ | 522 (2.7) | 383 (3.3) | 139 (1.8) |
| Sex |  |  |  |
| Male | 9567 (49.3) | 5726 (49.1) | 3841 (49.7) |
| Female | 9824 (50.7) | 5940 (50.9) | 3884 (50.3) |
| Province |  |  |  |
| Bac Ninh | 4137 (21.3) | 4137 (35.5) | 0 (0.0) |
| Dong Thap | 3004 (15.5) | 0 (0.0) | 3004 (38.9) |
| Hanoi | 112 (0.6) | 112 (1.0) | 0 (0.0) |
| Hung Yen | 5844 (30.1) | 5844 (50.1) | 0 (0.0) |
| Thanh Hoa | 1573 (8.1) | 1573 (13.5) | 0 (0.0) |
| Tien Giang | 2046 (10.6) | 0 (0.0) | 2046 (26.5) |
| Vinh Long | 2675 (13.8) | 0 (0.0) | 2675 (34.6) |
| Weight, kg, mean (SD) | 57.1 (9.6) | 55.8 (8.9) | 59.1 (10.2) |
| Height, cm, mean (SD) | 158.1 (7.9) | 157.9 (8.0) | 158.4 (7.8) |
| BMI, kg/m<sup>2</sup>, mean (SD) | 22.8 (3.2) | 22.3 (2.8) | 23.5 (3.5) |
| BMI, Asian cut-offs |  |  |  |
| <18.5 | 1367 (7.0) | 908 (7.8) | 459 (5.9) |
| 18.5–22.9 | 9435 (48.7) | 6253 (53.6) | 3182 (41.2) |
| 23.0–24.9 | 4356 (22.5) | 2613 (22.4) | 1743 (22.6) |
| 25.0–29.9 | 3821 (19.7) | 1794 (15.4) | 2027 (26.2) |
| ≥30.0 | 412 (2.1) | 98 (0.8) | 314 (4.1) |
| BMI, WHO cut-offs |  |  |  |
| <18.5 | 1367 (7.0) | 908 (7.8) | 459 (5.9) |
| 18.5–24.9 | 13791 (71.1) | 8866 (76.0) | 4925 (63.8) |
| 25.0–29.9 | 3821 (19.7) | 1794 (15.4) | 2027 (26.2) |
| ≥30.0 | 412 (2.1) | 98 (0.8) | 314 (4.1) |
| SBP, mmHg, mean (SD) | 129.3 (14.6) | 129.3 (15.3) | 129.2 (13.6) |
| DBP, mmHg, mean (SD) | 80.2 (9.6) | 80.5 (9.8) | 79.9 (9.3) |
| Pulse pressure, mmHg, mean (SD) | 49.1 (10.2) | 48.9 (10.3) | 49.3 (10.0) |
| Heart rate, bpm, mean (SD) | 83.4 (11.9) | 81.3 (11.9) | 86.7 (11.3) |
| Raised BP (≥140/90) | 4534 (23.4) | 2676 (22.9) | 1858 (24.1) |
| Known hypertension | 1997 (10.3) | 689 (5.9) | 1308 (16.9) |
| On antihypertensive treatment | 1662 (8.6) | 549 (4.7) | 1113 (14.4) |
| Diabetes (history or checklist) | 563 (2.9) | 250 (2.1) | 313 (4.1) |
| Smoking |  |  |  |
| Never or not reported | 13143 (67.8) | 7343 (62.9) | 5800 (75.1) |
| Current or former | 6248 (32.2) | 4323 (37.1) | 1925 (24.9) |
| Trial phase |  |  |  |
| 2 | 302 (1.6) | 151 (1.3) | 151 (2.0) |
| 3a | 600 (3.1) | 300 (2.6) | 300 (3.9) |
| 3b | 16117 (83.1) | 9642 (82.7) | 6475 (83.8) |
| 3c | 2372 (12.2) | 1573 (13.5) | 799 (10.3) |

Values are n (%) unless stated. SD, standard deviation. BMI, body mass index. SBP, systolic blood pressure. DBP, diastolic blood pressure. Raised BP, SBP 140 mmHg or more or DBP 90 mmHg or more at screening. Known hypertension, recorded history of hypertension or antihypertensive treatment.

### Adiposity on Asian and international cut-offs

Mean BMI was 23.5 kg/m² in the South and 22.3 kg/m² in the North. The whole southern BMI distribution was shifted to the right and had a heavier upper tail (Fig 1). On the Asian cut-off, 52.9% of southern and 38.6% of northern adults had a BMI of 23 kg/m² or more (age and sex-standardised 50.1% and 35.4%). On the international cut-off of 25 kg/m², the figures were 30.3% and 16.2% (Table 2). Using the Asian rather than the international cut-off doubled the share of adults classified as overweight or obese, from 21.8% to 44.3%. Obesity II (30 kg/m² or more) was five times as common in the South (4.1% versus 0.8%). Characteristics and BP by BMI category are shown in S1 Appendix, Tables S2 and S3.

**Fig 1.**
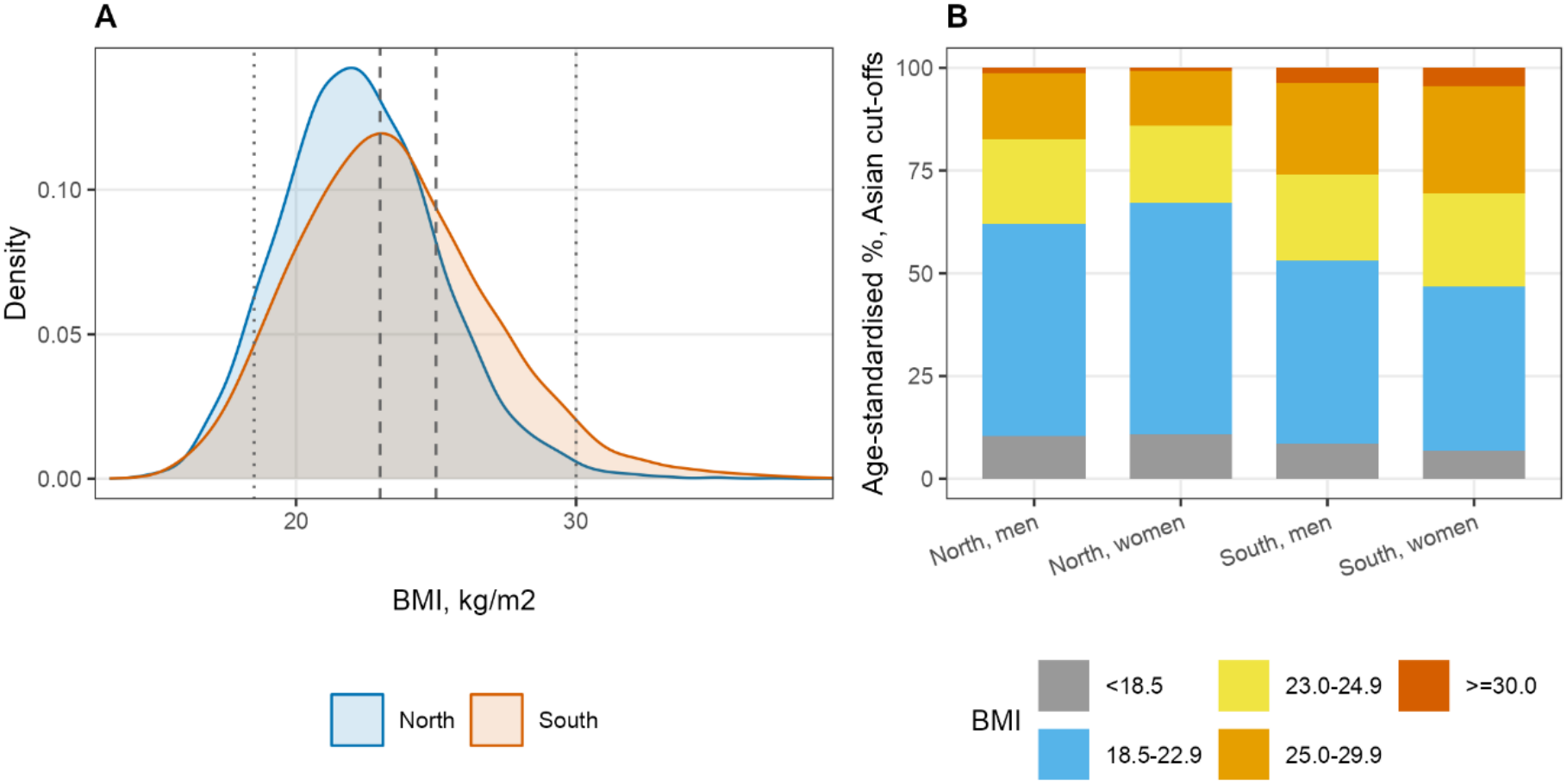
Distribution of BMI by region. (A) Kernel density of BMI in the North and the South. Dashed lines mark the Asian cut-offs of 23 and 25 kg/m² and dotted lines mark 18.5 and 30 kg/m². (B) Age-standardised distribution of Asian BMI categories by region and sex.

**Table 2.** Prevalence of BMI categories on Asian and international cut-offs by region.

| **BMI category** | **North, n (%)** | **North, standardised % (95% CI)** | **South, n (%)** | **South, standardised % (95% CI)** |
|---|---|---|---|---|
| **Asian cut-offs, kg/m<sup>2</sup>** |  |  |  |  |
| <18.5 | 908 (7.8) | 10.6 (9.8 to 11.4) | 459 (5.9) | 7.7 (6.9 to 8.6) |
| 18.5–22.9 | 6253 (53.6) | 54.0 (52.8 to 55.1) | 3182 (41.2) | 42.1 (40.8 to 43.5) |
| 23.0–24.9 | 2613 (22.4) | 19.7 (18.9 to 20.5) | 1743 (22.6) | 21.9 (20.8 to 23.0) |
| 25.0–29.9 | 1794 (15.4) | 14.8 (14.0 to 15.6) | 2027 (26.2) | 24.1 (23.0 to 25.2) |
| ≥30.0 | 98 (0.8) | 1.0 (0.7 to 1.2) | 314 (4.1) | 4.1 (3.6 to 4.6) |
| **International cut-offs, kg/m<sup>2</sup>** |  |  |  |  |
| 18.5–24.9 | 8866 (76.0) | 73.7 (72.7 to 74.7) | 4925 (63.8) | 64.1 (62.8 to 65.3) |
| 25.0–29.9 | 1794 (15.4) | 14.8 (14.0 to 15.6) | 2027 (26.2) | 24.1 (23.0 to 25.2) |
| ≥30.0 | 98 (0.8) | 1.0 (0.7 to 1.2) | 314 (4.1) | 4.1 (3.6 to 4.6) |
| **Overweight or obesity** |  |  |  |  |
| BMI ≥23 (Asian cut-off) | 4505 (38.6) | 35.4 (34.4 to 36.5) | 4084 (52.9) | 50.1 (48.8 to 51.4) |
| BMI ≥25 (international cut-off) | 1892 (16.2) | 15.7 (14.9 to 16.5) | 2341 (30.3) | 28.2 (27.0 to 29.4) |

Standardised prevalence was directly standardised for age and sex to the WHO world standard population. Asian cut-offs from the WHO Western Pacific Region (2000), international cut-offs from WHO (2000). Results by sex are in S1 Appendix, Table S4.

The regional BMI gap widened across the distribution. After adjustment for age, sex and smoking, southern adults had a BMI 0.35 kg/m² (95% CI -0.03 to 0.73) higher at the 10th percentile, 0.92 kg/m² (0.50 to 1.33) higher at the median and 2.01 kg/m² (1.37 to 2.66) higher at the 90th percentile. The gap was larger in women (mean 1.51 kg/m², 1.11 to 1.90) than in men (0.60 kg/m², -0.01 to 1.21) (S1 Appendix, Table S5).

### BMI and BP across the BP distribution

In adults not on treatment, each 1 kg/m² of BMI was associated with 0.91 mmHg (0.74 to 1.07) higher mean SBP and 0.60 mmHg (0.47 to 0.73) higher mean DBP (Table 3). The SBP slope was larger in the lower half of the distribution (1.00 mmHg at the 10th and 25th percentiles) than at the 75th percentile (0.73 mmHg), and the slopes differed across quantiles (P < 0.001). DBP slopes were close to 0.6 mmHg at every quantile (P = 0.16) (S1 Appendix, Table S6).

**Table 3.** Change in SBP and DBP (mmHg) per 1 kg/m² BMI across the BP distribution in adults not on antihypertensive treatment (n = 17,729).

|  | **Q10** | **Q25** | **Q50** | **Q75** | **Q90** | **Mean** |
|---|---|---|---|---|---|---|
| **SBP** |  |  |  |  |  |  |
| Overall | 1.00<br>(0.78 to 1.21) | 1.00<br>(0.85 to 1.14) | 0.86<br>(0.69 to 1.03) | 0.73<br>(0.57 to 0.89) | 0.85<br>(0.65 to 1.05) | 0.91<br>(0.74 to 1.07) |
| North | 0.82<br>(0.58 to 1.07) | 0.90<br>(0.73 to 1.06) | 0.70<br>(0.51 to 0.90) | 0.58<br>(0.41 to 0.75) | 0.65<br>(0.41 to 0.90) | 0.76<br>(0.56 to 0.97) |
| South | 1.16<br>(0.91 to 1.41) | 1.11<br>(0.97 to 1.25) | 1.01<br>(0.87 to 1.15) | 0.88<br>(0.76 to 0.99) | 1.03<br>(0.85 to 1.21) | 1.06<br>(0.97 to 1.16) |
| South minus North | 0.34<br>(-0.02 to 0.69) | 0.21<br>(-0.01 to 0.43) | 0.30<br>(0.06 to 0.55) | 0.30<br>(0.09 to 0.50) | 0.37<br>(0.06 to 0.69) | 0.30<br>(0.07 to 0.54) |
| **DBP** |  |  |  |  |  |  |
| Overall | 0.58<br>(0.45 to 0.70) | 0.61<br>(0.47 to 0.75) | 0.59<br>(0.48 to 0.70) | 0.55<br>(0.37 to 0.73) | 0.61<br>(0.41 to 0.81) | 0.60<br>(0.47 to 0.73) |
| North | 0.50<br>(0.32 to 0.68) | 0.57<br>(0.35 to 0.79) | 0.55<br>(0.39 to 0.70) | 0.46<br>(0.27 to 0.66) | 0.50<br>(0.20 to 0.81) | 0.53<br>(0.36 to 0.69) |
| South | 0.63<br>(0.55 to 0.71) | 0.63<br>(0.46 to 0.80) | 0.63<br>(0.48 to 0.77) | 0.67<br>(0.50 to 0.83) | 0.74<br>(0.55 to 0.92) | 0.68<br>(0.55 to 0.81) |
|  | **Q10** | **Q25** | **Q50** | **Q75** | **Q90** | **Mean** |
| South minus North | 0.13<br>(-0.07 to 0.32) | 0.06<br>(-0.22 to 0.35) | 0.08<br>(-0.15 to 0.31) | 0.20<br>(-0.05 to 0.45) | 0.23<br>(-0.14 to 0.60) | 0.15<br>(-0.06 to 0.36) |

Quantile regression adjusted for age (natural spline), sex and smoking, and for region in the overall model. 95% CI from the wild gradient bootstrap clustered by site. Mean, ordinary least squares with site-clustered standard errors. Q10 to Q90, 10th to 90th percentiles. Results by sex are in S1 Appendix, Table S7.

The SBP slope was steeper in the South at every quantile (Fig 2). The mean slope was 1.06 mmHg (0.97 to 1.16) in the South and 0.76 mmHg (0.56 to 0.97) in the North, a difference of 0.30 mmHg (0.07 to 0.54). The difference was 0.30 mmHg at the median and 75th percentile and 0.37 mmHg (0.06 to 0.69) at the 90th percentile. It was similar in men (0.31 mmHg) and women (0.29 mmHg) (S1 Appendix, Table S7). For DBP the southern slope was also higher, but the difference of 0.15 mmHg (-0.06 to 0.36) was compatible with no difference. Linear quantile mixed models with a site random intercept gave the same pattern, with median SBP slopes of 1.00 mmHg in the South and 0.80 mmHg in the North (S1 Appendix, Tables S8 and S9).

**Fig 2.**
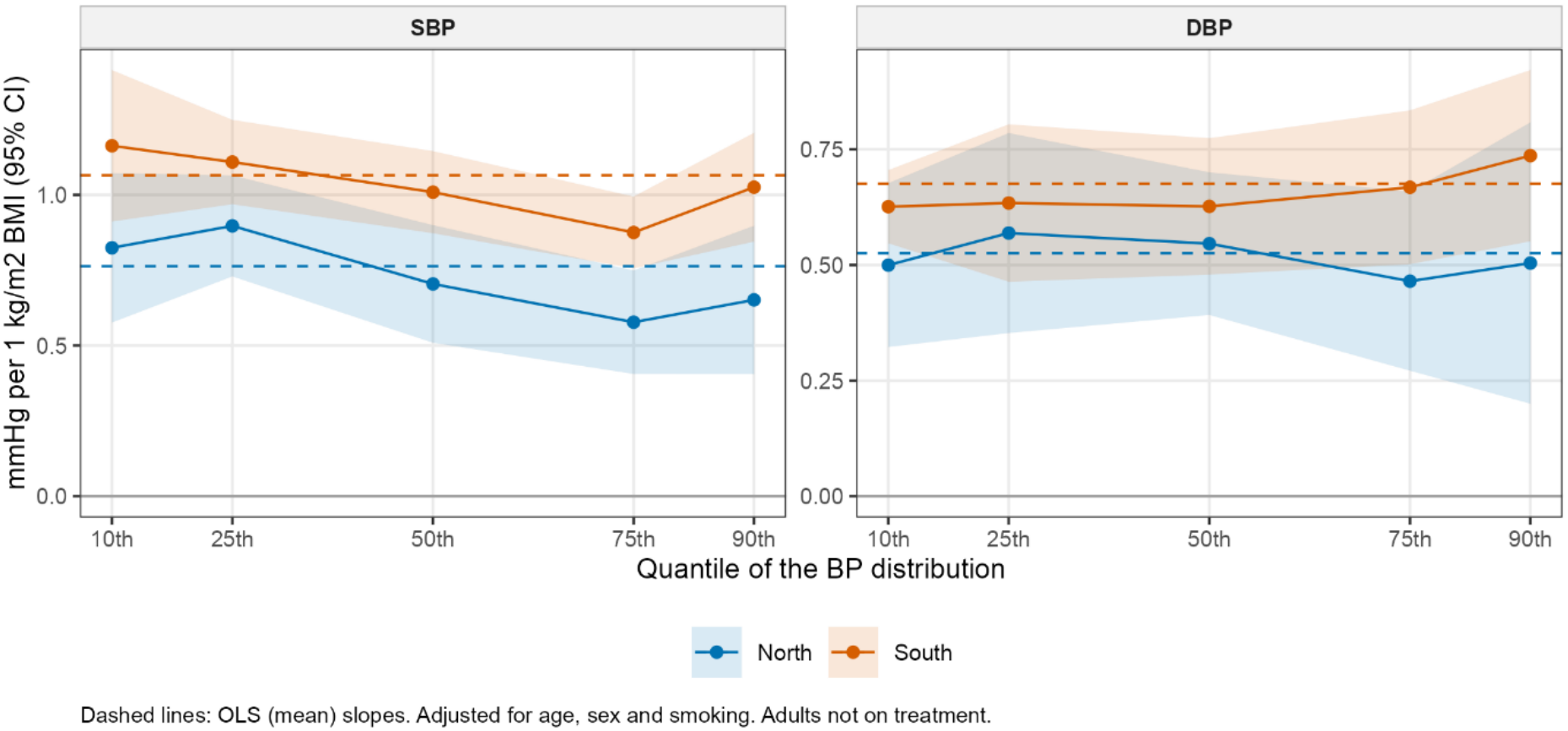
BMI slopes for SBP and DBP across the BP distribution by region. Quantile regression slopes (mmHg per 1 kg/m²) at the 10th to 90th percentiles, adjusted for age, sex and smoking, in adults not on antihypertensive treatment. Shaded bands are 95% CI from the wild gradient bootstrap clustered by site. Dashed lines show the mean (ordinary least squares) slopes.

Compared with a BMI of 18.5 to 22.9 kg/m², mean SBP was 2.4 mmHg (1.9 to 2.9) higher at 23.0 to 24.9 kg/m², 5.4 mmHg (4.2 to 6.6) higher at 25.0 to 29.9 kg/m² and 8.9 mmHg (6.9 to 10.9) higher at 30 kg/m² or more. Even the Asian overweight band shifted every part of the SBP distribution upward, by 1.8 to 2.6 mmHg (S1 Appendix, Table S10). Spline curves showed that the upper SBP quantiles kept rising beyond 25 kg/m² in southern men and women, while in northern adults they levelled off (Fig 3).

**Fig 3.**
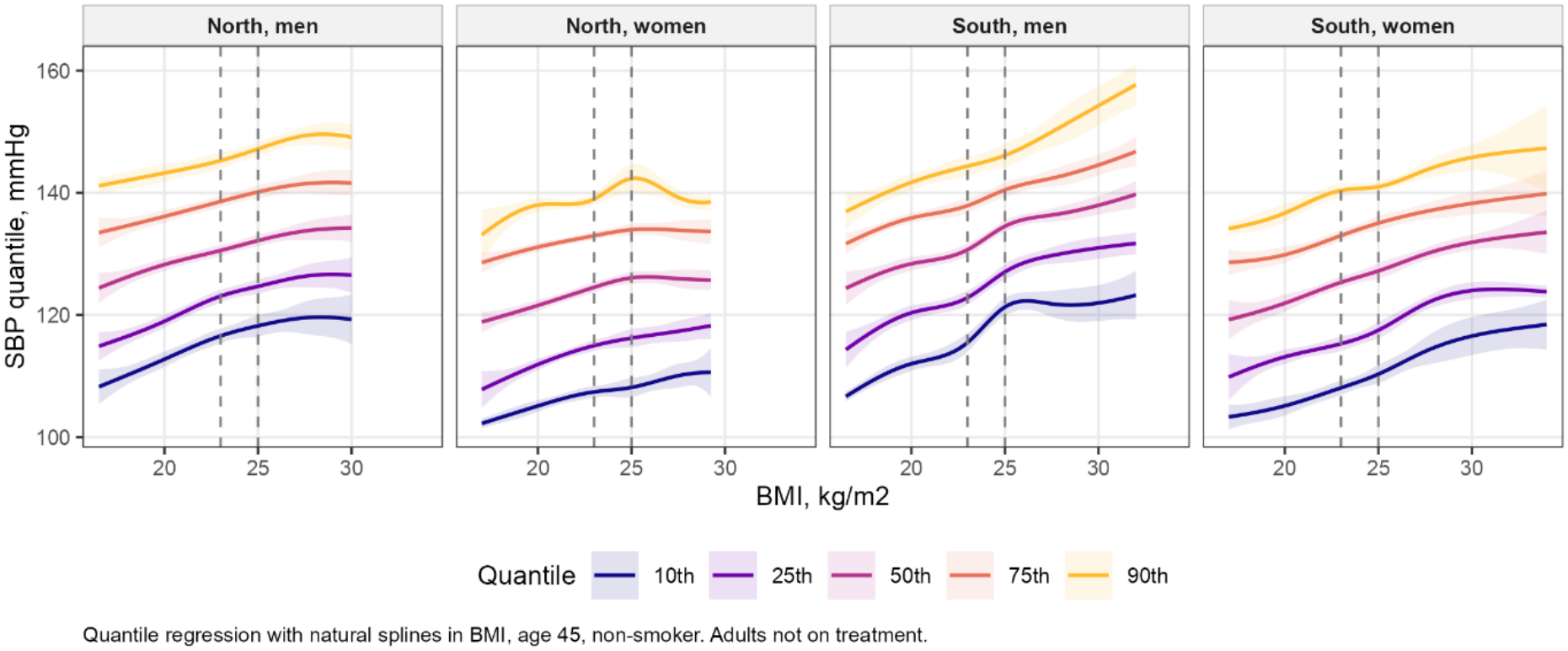
Predicted SBP percentiles by BMI, region and sex. Quantile regression with natural splines of BMI for a non-smoking adult aged 45 years, in adults not on antihypertensive treatment. Curves are restricted to the 1st to 99th BMI percentiles of each group. Dashed lines mark 23 and 25 kg/m².

### Shape of the curves

In the GAMs, the northern SBP curve was non-linear (effective degrees of freedom 3.50) and flattened above about 26 kg/m², whereas the southern curve was close to linear (1.93), and the two shapes differed (P < 0.001) (Fig 4 and S1 Appendix, Table S11). For DBP the southern curve was linear and the regional shapes did not differ (P = 0.13). At the same BMI, regional differences in SBP were small between 20 and 25 kg/m², but at 30 kg/m² southern SBP was 3.59 mmHg (0.60 to 6.59) higher than northern SBP and pulse pressure was 3.18 mmHg (1.05 to 5.30) higher (S1 Appendix, Table S12). Heart rate was about 3.5 beats per minute higher in the South at every BMI level, with confidence intervals that crossed zero at most points. Relative to a BMI of 22 kg/m², the odds of raised BP at 30 kg/m² were about 2.0 times higher in the North and 3.0 times higher in the South (Fig 4C).

**Fig 4.**
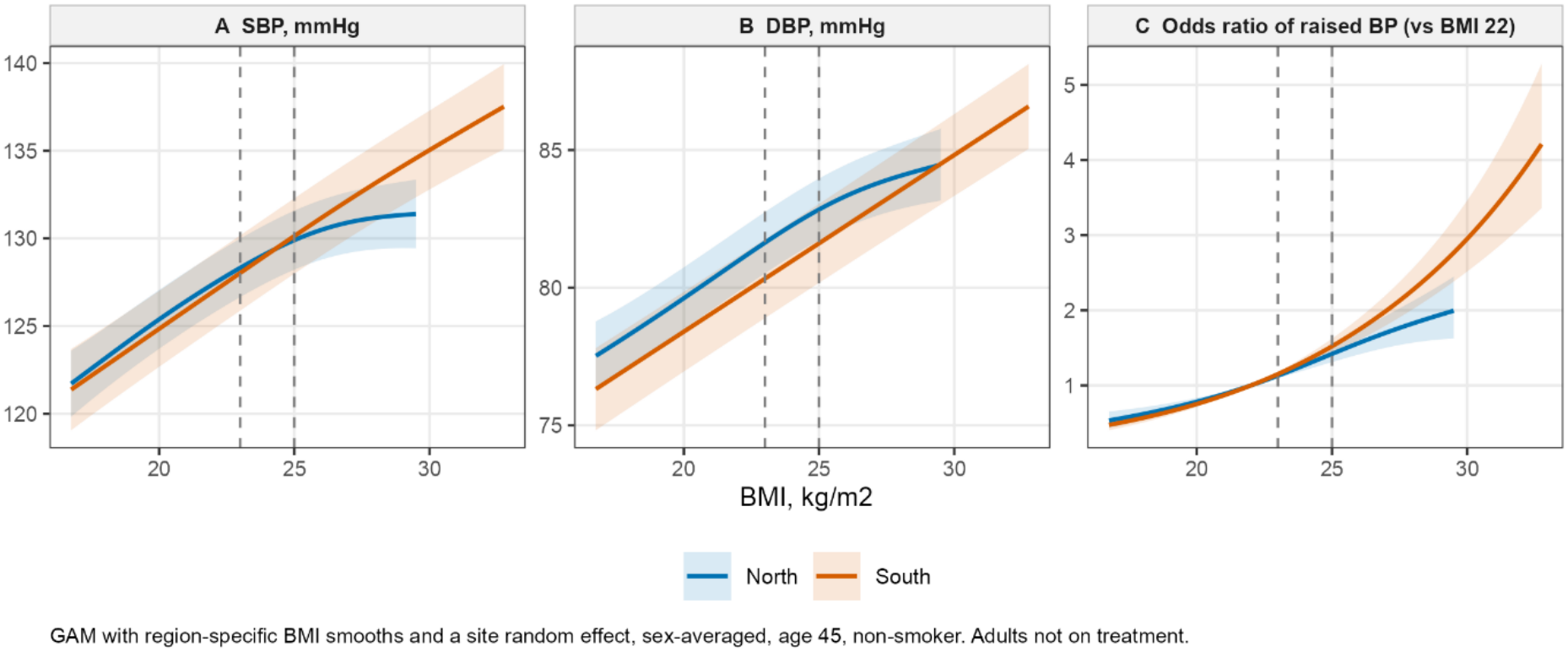
Shape of the BMI to BP relationship by region. Generalised additive models with region-specific BMI smooths and a site random effect, for a non-smoking adult aged 45 years averaged over sex, in adults not on antihypertensive treatment. (A) SBP. (B) DBP. (C) Odds ratio of raised BP relative to a BMI of 22 kg/m². Shaded bands are 95% CI.

### Prevalence ratios and attributable fractions

Raised BP increased with each Asian BMI category, and the increase was steeper in the South (Table 4). At 30 kg/m² or more, the PR was 2.96 (2.42 to 3.60) in the South and 1.76 (1.04 to 2.96) in the North. Per 1 kg/m², the PR was 1.11 (1.10 to 1.12) in the South and 1.07 (1.05 to 1.09) in the North (P for interaction < 0.001).

**Table 4.**
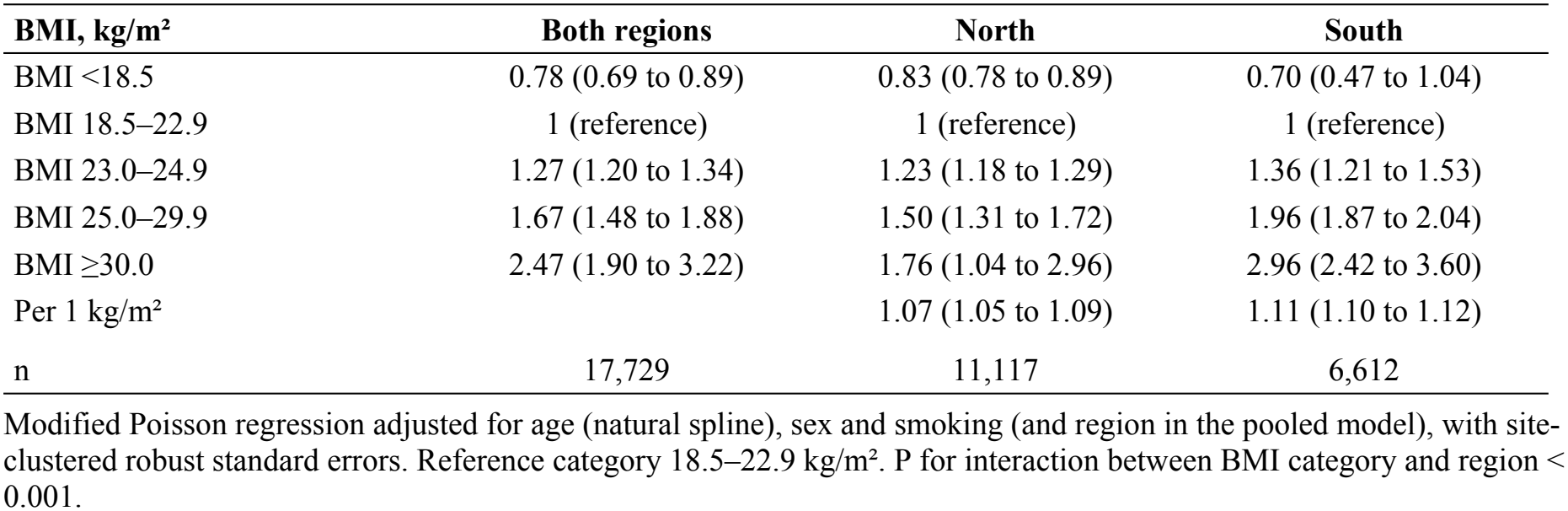
Adjusted prevalence ratios for raised BP by BMI category in adults not on antihypertensive treatment.

| **BMI, kg/m<sup>2</sup>** | **Both regions** | **North** | **South** |
|---|---|---|---|
| BMI <18.5 | 0.78 (0.69 to 0.89) | 0.83 (0.78 to 0.89) | 0.70 (0.47 to 1.04) |
| BMI 18.5–22.9 | 1 (reference) | 1 (reference) | 1 (reference) |
| BMI 23.0–24.9 | 1.27 (1.20 to 1.34) | 1.23 (1.18 to 1.29) | 1.36 (1.21 to 1.53) |
| BMI 25.0–29.9 | 1.67 (1.48 to 1.88) | 1.50 (1.31 to 1.72) | 1.96 (1.87 to 2.04) |
| BMI ≥30.0 | 2.47 (1.90 to 3.22) | 1.76 (1.04 to 2.96) | 2.96 (2.42 to 3.60) |
| Per 1 kg/m<sup>2</sup> |  | 1.07 (1.05 to 1.09) | 1.11 (1.10 to 1.12) |
| n | 17,729 | 11,117 | 6,612 |

Modified Poisson regression adjusted for age (natural spline), sex and smoking (and region in the pooled model), with site-clustered robust standard errors. Reference category 18.5–22.9 kg/m<sup>2</sup>. P for interaction between BMI category and region < 0.001.

Moving every adult with a BMI of 23 kg/m² or more to 18.5 to 22.9 kg/m² would lower the prevalence of raised BP by 17.5% (14.9 to 20.3) overall, 27.7% (23.0 to 32.1) in the South and 11.5% (8.3 to 14.6) in the North (Table 5 and Fig 5). Moving only the adults with a BMI of 25 kg/m² or more to 23.0 to 24.9 kg/m², which is what the international cut-off targets, would remove less than half of that, 7.4% (5.5 to 9.3) overall and 3.5% (1.6 to 5.4) in the North. For hypertension in all adults, the PAF for a BMI of 23 kg/m² or more was 18.8% (16.8 to 21.1) overall, 26.3% in the South and 12.3% in the North. Intervals that resampled whole sites were similar (S1 Appendix, Table S13).

**Fig 5.**
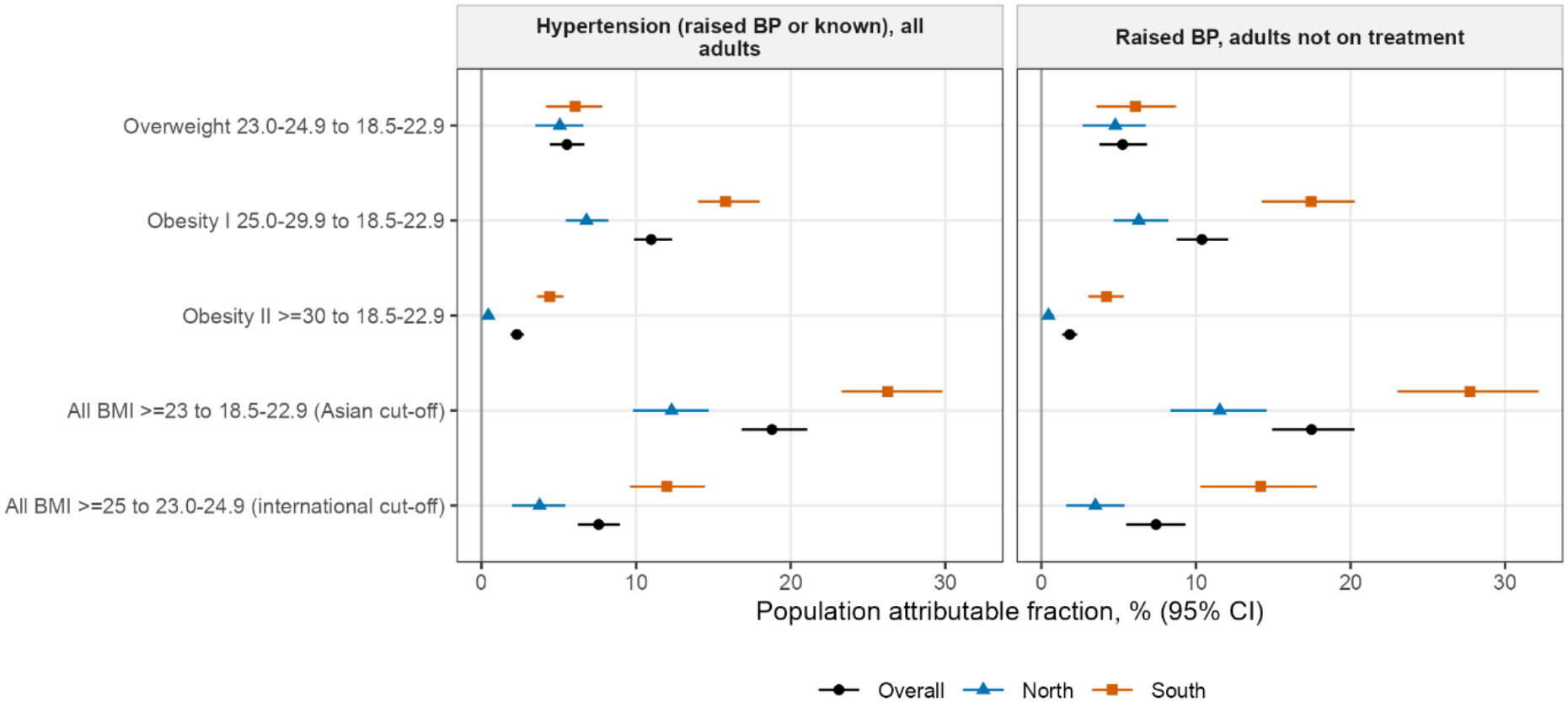
Population attributable fractions of raised BP and hypertension by BMI scenario and region. Each scenario moves everyone in the stated BMI categories to the reference category. Points are estimates and bars are 95% CI from 500 bootstrap samples resampling participants within sites.

**Table 5.** Population attributable fractions (%) of raised BP and hypertension under counterfactual BMI scenarios.

| **Scenario** | **Overall** | **North** | **South** |
|---|---|---|---|
| **Raised BP, adults not on treatment** |  |  |  |
| Overweight 23.0–24.9 moved to 18.5–22.9 | 5.3 (3.8 to 6.8) | 4.8 (2.7 to 6.8) | 6.1 (3.6 to 8.7) |
| Obesity I 25.0–29.9 moved to 18.5–22.9 | 10.4 (8.8 to 12.1) | 6.3 (4.7 to 8.2) | 17.4 (14.3 to 20.3) |
| Obesity II ≥30 moved to 18.5–22.9 | 1.8 (1.3 to 2.3) | 0.5 (0.1 to 0.8) | 4.2 (3.0 to 5.3) |
| All BMI ≥23 moved to 18.5–22.9 (Asian cut-off) | 17.5 (14.9 to 20.3) | 11.5 (8.3 to 14.6) | 27.7 (23.0 to 32.1) |
| All BMI ≥25 moved to 23.0–24.9 (international cut-off) | 7.4 (5.5 to 9.3) | 3.5 (1.6 to 5.4) | 14.2 (10.3 to 17.8) |
| **Hypertension, all adults** |  |  |  |
| Overweight 23.0–24.9 moved to 18.5–22.9 | 5.5 (4.4 to 6.7) | 5.1 (3.5 to 6.6) | 6.1 (4.2 to 7.8) |
| Obesity I 25.0–29.9 moved to 18.5–22.9 | 11.0 (9.9 to 12.3) | 6.8 (5.5 to 8.2) | 15.8 (14.0 to 18.0) |
| Obesity II ≥30 moved to 18.5–22.9 | 2.3 (1.9 to 2.8) | 0.4 (0.1 to 0.8) | 4.4 (3.6 to 5.3) |
| All BMI ≥23 moved to 18.5–22.9 (Asian cut-off) | 18.8 (16.8 to 21.1) | 12.3 (9.8 to 14.7) | 26.3 (23.3 to 29.8) |
| All BMI ≥25 moved to 23.0–24.9 (international cut-off) | 7.6 (6.2 to 9.0) | 3.8 (2.0 to 5.4) | 12.0 (9.6 to 14.4) |

g-computation from a logistic model with region-specific BMI category effects, adjusted for age, sex and smoking. 95% CI from 500 bootstrap samples resampling participants within sites. Intervals from resampling whole sites are in S1 Appendix, Table S13.

### Decomposition of the regional gaps

Mean SBP was 0.94 mmHg (0.52 to 1.32) lower in the South (Table 6 and Fig 6). The younger age of southern adults accounted for -2.40 mmHg, while their higher BMI added 0.86 mmHg (0.75 to 0.97) and less smoking added 0.17 mmHg. The BMI contribution was similar across the SBP distribution (0.51 to 0.99 mmHg). At the 90th percentile, southern SBP was 4.66 mmHg lower, mostly because of age (-3.59 mmHg). The regional BMI gap of 0.99 kg/m² was largely unexplained by age, sex and smoking (0.85 kg/m² unexplained), and the unexplained part grew from 0.22 kg/m² at the 10th percentile to 1.65 kg/m² at the 90th. With whole sites resampled, the BMI contribution to the SBP gap stayed positive (0.86 mmHg, 0.38 to 1.53), but the total SBP gap became compatible with no difference (S1 Appendix, Table S15).

**Fig 6.**
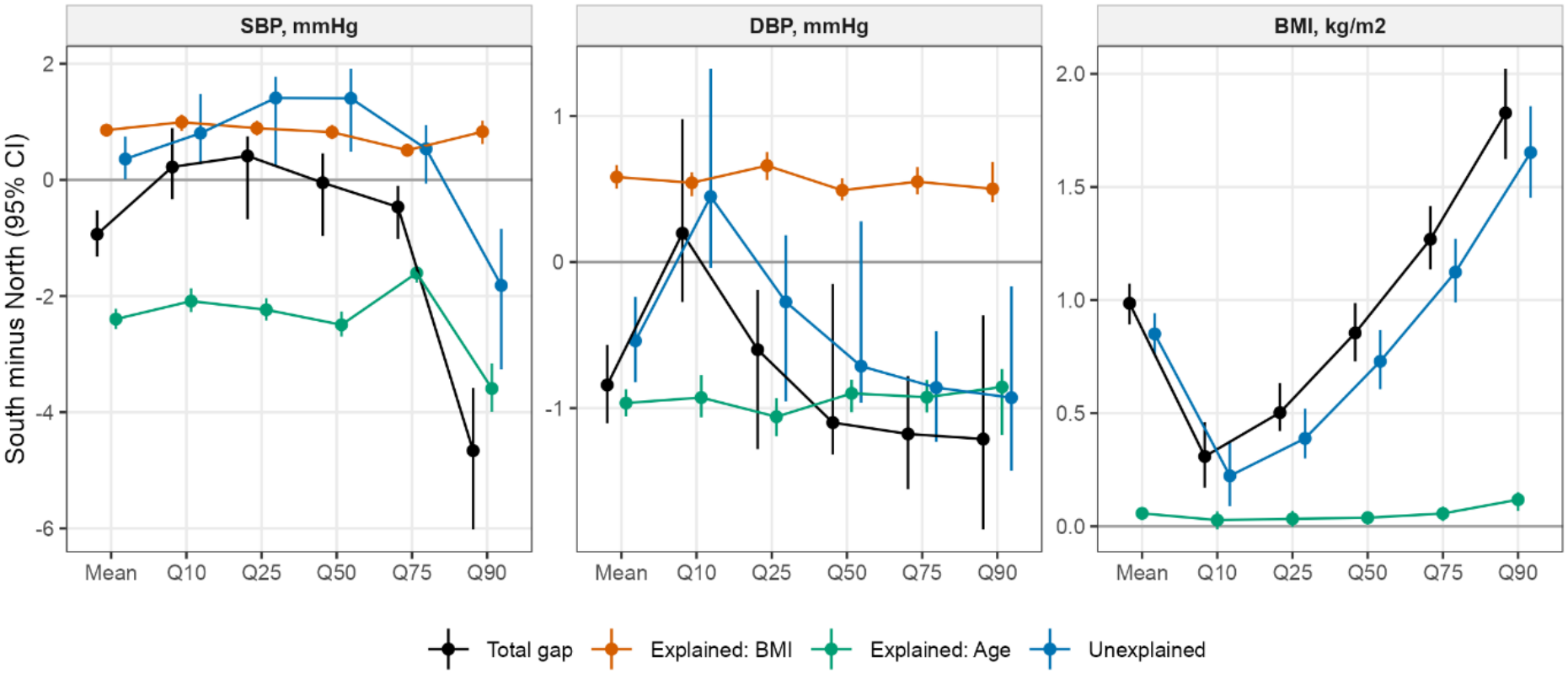
Decomposition of the South minus North gap in SBP, DBP and BMI. Recentred influence function decomposition at the mean and at the 10th to 90th percentiles. The total gap is split into the parts explained by BMI and by age and the unexplained part (sex and smoking contributions are small and shown in Table 6 and S1 Appendix, Table S14). Bars are 95% CI from 500 bootstrap samples resampling participants within sites.

**Table 6.** Decomposition of the South minus North gap in SBP (adults not on treatment) and BMI (all adults) at the mean and across the distribution.

| **Component** | **Mean** | **Q10** | **Q25** | **Q50** | **Q75** | **Q90** |
|---|---|---|---|---|---|---|
| **SBP, mmHg** |  |  |  |  |  |  |
| Total gap | -0.94<br>(-1.32 to -0.52) | 0.22<br>(-0.33 to 0.89) | 0.41<br>(-0.68 to 0.75) | -0.05<br>(-0.96 to 0.46) | -0.47<br>(-1.02 to -0.10) | -4.66<br>(-6.01 to -3.58) |
| Explained: Age | -2.40<br>(-2.57 to -2.22) | -2.09<br>(-2.28 to -1.87) | -2.24<br>(-2.42 to -2.04) | -2.50<br>(-2.70 to -2.27) | -1.60<br>(-1.77 to -1.48) | -3.59<br>(-3.99 to -3.16) |
| Explained: Sex | 0.08<br>(-0.02 to 0.18) | 0.11<br>(-0.03 to 0.25) | 0.09<br>(-0.03 to 0.21) | 0.07<br>(-0.02 to 0.16) | 0.04<br>(-0.01 to 0.08) | 0.06<br>(-0.01 to 0.14) |
| Explained: Smoking | 0.17<br>(0.10 to 0.24) | 0.41<br>(0.29 to 0.54) | 0.26<br>(0.17 to 0.37) | 0.15<br>(0.07 to 0.24) | 0.06<br>(-0.02 to 0.12) | -0.14<br>(-0.34 to 0.04) |
| Explained: BMI | 0.86<br>(0.75 to 0.97) | 0.99<br>(0.84 to 1.12) | 0.89<br>(0.77 to 1.02) | 0.82<br>(0.70 to 0.95) | 0.51<br>(0.44 to 0.62) | 0.83<br>(0.62 to 1.02) |
| Explained, total | -1.30<br>(-1.50 to -1.08) | -0.58<br>(-0.82 to -0.34) | -1.00<br>(-1.24 to -0.78) | -1.45<br>(-1.69 to -1.21) | -1.00<br>(-1.18 to -0.84) | -2.84<br>(-3.34 to -2.39) |
| Unexplained | 0.36<br>(0.01 to 0.75) | 0.80<br>(0.27 to 1.48) | 1.41<br>(0.25 to 1.78) | 1.40<br>(0.49 to 1.91) | 0.53<br>(-0.06 to 0.94) | -1.82<br>(-3.26 to -0.84) |
| **BMI, kg/m<sup>2</sup>** |  |  |  |  |  |  |
| Total gap | 0.99<br>(0.89 to 1.07) | 0.31<br>(0.17 to 0.46) | 0.50<br>(0.42 to 0.63) | 0.85<br>(0.73 to 0.99) | 1.27<br>(1.14 to 1.42) | 1.83<br>(1.62 to 2.02) |
| Explained: Age | 0.06<br>(0.03 to 0.08) | 0.03<br>(-0.01 to 0.07) | 0.03<br>(-0.00 to 0.07) | 0.04<br>(0.01 to 0.06) | 0.06<br>(0.02 to 0.09) | 0.12<br>(0.07 to 0.15) |
| Explained: Sex | 0.00<br>(-0.00 to 0.00) | -0.00<br>(-0.00 to 0.00) | -0.00<br>(-0.00 to 0.00) | 0.00<br>(-0.00 to 0.01) | 0.00<br>(-0.00 to 0.01) | 0.00<br>(-0.00 to 0.01) |
| Explained: Smoking | 0.08<br>(0.06 to 0.09) | 0.06<br>(0.03 to 0.08) | 0.08<br>(0.05 to 0.10) | 0.09<br>(0.06 to 0.11) | 0.09<br>(0.05 to 0.11) | 0.06<br>(0.02 to 0.09) |
| Explained, total | 0.13<br>(0.10 to 0.16) | 0.09<br>(0.04 to 0.13) | 0.11<br>(0.07 to 0.15) | 0.13<br>(0.09 to 0.16) | 0.15<br>(0.10 to 0.18) | 0.17<br>(0.12 to 0.22) |
| Unexplained | 0.85<br>(0.75 to 0.94) | 0.22<br>(0.09 to 0.38) | 0.39<br>(0.30 to 0.52) | 0.73<br>(0.61 to 0.87) | 1.12<br>(0.99 to 1.27) | 1.65<br>(1.45 to 1.86) |

Recentred influence function regression on age, sex, smoking and BMI (BMI terms for SBP only) in the pooled sample. Negative values mean lower values in the South. 95% CI from 500 bootstrap samples resampling participants within sites. DBP results and intervals from resampling whole sites are in S1 Appendix, Tables S14 and S15.

### BMI cut-offs for raised BP

The BMI value that best separated adults with and without raised BP was 23.0 kg/m² overall (95% CI 21.4 to 23.6), 21.4 kg/m² (21.2 to 23.1) in the North and 23.5 kg/m² (22.6 to 24.8) in the South (S1 Appendix, Table S16). It was highest in southern women (24.5 kg/m²).

Discrimination was modest everywhere (AUC 0.57 to 0.64). At 23 kg/m², sensitivity was 63.4% and specificity 53.4% in the South, compared with 45.9% and 64.2% in the North.

### Variation between sites

Sites explained 4.9% of the variance in BMI, and region explained 69.6% of that between-site variance (S1 Appendix, Table S17). Sites explained 3.6% of the variance in SBP. The BMI to SBP slope varied between sites (standard deviation 0.157 mmHg per kg/m², P < 0.001), from 0.67 to 1.14 mmHg per kg/m² in the North and from 0.87 to 1.13 mmHg per kg/m² in the South. The flattest slope was at the largest northern site (S1 Appendix, Table S18 and Fig S5).

### Sensitivity analyses and measurement quality

The regional difference in SBP slopes held in every sensitivity analysis (S1 Appendix, Table S19). It was larger when 15/10 mmHg was added to the BP of treated adults (1.33 versus 0.89 mmHg per kg/m²) and when sites with strong terminal digit preference were excluded (1.14 versus 0.66 mmHg per kg/m²). It was unchanged with two-occasion BP (1.07 versus 0.76), after excluding known hypertension (1.05 versus 0.75) and after adjusting for diabetes and heart rate (1.00 versus 0.76). Weight was recorded as a whole number of kilograms for 87% to 100% of participants at southern sites and for 12% to 100% at northern sites, and the share of SBP readings ending in 0 ranged from 10.5% to 37.9% across sites (S1 Appendix, Table S20).

## Discussion

In this large multisite sample of Vietnamese adults, adiposity rose from North to South, and so did its cost in BP. Southern adults had a BMI distribution shifted to the right with a much heavier upper tail, and more than half had a BMI of 23 kg/m² or more. Each unit of BMI carried about 40% more SBP in the South than in the North, and the southern curve kept climbing at BMI levels where the northern curve levelled off. As a result, BMI at or above the Asian cut-off accounted for more than a quarter of raised BP in the South and about a tenth in the North. The international cut-off of 25 kg/m² captured less than half of this burden.

Our findings support the Asian cut-off of 23 kg/m² at the population level. The data-driven optimal cut-off for the whole sample was exactly 23.0 kg/m², and SBP was already 2.4 mmHg higher in the Asian overweight band than in the normal band. This is consistent with the lower BMI at which Asian populations accumulate body fat and cardiometabolic risk [4,5] and with earlier evidence that Vietnamese adults need lower cut-offs than East Asians [8]. The regional optima, however, were 21.4 kg/m² in the North and 23.5 kg/m² in the South, and BMI discriminated poorly between adults with and without raised BP (AUC below 0.65). BMI cut-offs are therefore better used as population targets than as individual screening tools. This fits the observation that BMI raised the whole SBP distribution, including its lower tail. A population strategy that shifts the whole BMI distribution would prevent more raised BP than one that targets only adults with obesity [17].

Several mechanisms could explain the steeper southern gradient. Fat distribution may differ, with more visceral fat at the same BMI, which links adiposity to renal sodium retention and sympathetic activation [3]. The higher heart rate of southern adults at every BMI level fits greater sympathetic tone, although measurement conditions could also differ between sites. Diet differs between the Red River and Mekong Deltas, and the larger regional BMI gap in women and in the upper tail suggests that environmental exposures are concentrated in some groups. The northern plateau above 26 kg/m² rests on fewer adults, since fewer than 1% of northern adults had a BMI of 30 kg/m² or more, and it may also reflect selective treatment. Adjusting for treatment, however, made the regional difference larger rather than smaller.

The decomposition clarifies why mean BP did not differ between regions despite more adiposity in the South. Southern adults were four years younger on average, and age lowered their expected SBP by 2.4 mmHg. Their extra BMI raised it by close to 1 mmHg at every quantile. As the southern population ages with its current adiposity, the regional BP gap may reverse. The BMI gap itself was barely explained by age, sex and smoking and was largest in the upper tail, which points to regional differences in diet, activity and the food environment rather than demography. Our quantile results differ from studies of BMI determinants in high-income settings, where risk factors act more strongly at the top of the distribution [16]. Here the BMI to SBP slope was, if anything, larger in the lower half of the SBP distribution overall, while the regional difference was most visible at the median and above.

The public health implications are direct. National surveys show that overweight and hypertension in Vietnam are rising together [9–11] and that treatment and control remain low [12]. Our results suggest that hypertension prevention should use the Asian cut-off of 23 kg/m², and that the Mekong Delta deserves priority for weight-related prevention because it combines more adiposity, a steeper BP gradient and a younger population that has not yet reached the ages of highest BP. The higher treatment rate in the South shows that BP care is already reaching more people there, and integrating weight management into this care could pay off.

This study has several strengths. It is one of the largest studies of BMI and BP in Vietnam, with weight, height and BP measured under one trial protocol at 17 sites. We used methods that describe the whole BP distribution, accounted for clustering by site with bootstrap methods suited to few clusters, and checked the results with mixed models, smooth curves and eleven sensitivity analyses.

There are also limitations. Trial participants were volunteers and do not represent the general population, although the trial enrolled adults with stable chronic conditions. The six southern sites came from three Mekong Delta provinces, and the North was dominated by Hung Yen and Bac Ninh, so the results describe a contrast between these areas rather than whole regions. Region cannot be separated from site-level differences in measurement, and we found strong terminal digit preference and weight rounding at some sites. Results were robust to dithering, to excluding sites with heavy digit preference and to two-occasion BP, and rounding of weight to the nearest kilogram adds random error to BMI that is unlikely to depend on BP. BP was measured on one occasion at screening, which overstates raised BP compared with a clinical diagnosis. We had no waist circumference, diet, physical activity, alcohol, income or urban residence data, so the unexplained regional gaps cannot be attributed to specific causes. Treatment and known hypertension came from recorded history. The cross-sectional design does not allow causal conclusions, and PAF estimates assume that the BMI to BP associations are causal. Finally, the intervals that resampled whole sites were wider, as expected with six southern sites, but the main conclusions held.

## Conclusions

In Vietnamese adults, adiposity and the BP cost of each unit of BMI increase from North to South. The Asian cut-off of 23 kg/m² identifies most of the raised BP attributable to excess weight, about twice the share identified by the international cut-off, and the Mekong Delta should be a priority for weight-related hypertension prevention.

## Acknowledgments

We thank the trial participants and the investigators and staff at all study sites. and Vinbiocare Biotechnology Joint Stock Company, Vietnam and Arcturus Therapeutics for access to the trial data.

## Author contributions (CRediT)

Nhan Thi Ho: Conceptualization, Data curation, Formal analysis, Methodology, Software, Visualization, Writing – original draft, Writing – review and editing.

Cuong Ta Do: Supervision, Writing – review and editing.

## Data availability

The individual participant data are owned by the trial sponsor. The authors do not have permission to share data. Analysis code is available from the corresponding author.

## Declaration of AI use

The authors performed the analyses, generated and interpreted the results, wrote manuscript and are fully responsible for all contents. The authors use AI tool for grammar checking and language editing during the preparation of the manuscript.

## Supporting information

**S1 Checklist.** STROBE checklist for cross-sectional studies.

**S1 Appendix.** Supplementary tables and figures. Table S1, participant flow. Table S2, characteristics by BMI category. Table S3, BP by BMI category and region. Table S4, prevalence of BMI categories by region and sex. Table S5, regional BMI gap across the BMI distribution. Table S6, test of equal slopes across quantiles. Table S7, quantile regression BMI slopes by region and sex. Tables S8 and S9, linear quantile mixed models. Table S10, BP differences by BMI category across quantiles. Tables S11 and S12, generalised additive models. Table S13, attributable fractions with site-resampled intervals. Tables S14 and S15, full decomposition results. Table S16, optimal BMI cut-offs. Tables S17 and S18, variation between sites. Table S19, sensitivity analyses. Table S20, measurement quality by site. Figs S1 to S5, DBP percentile curves, regional BMI gap by quantile, slope of the GAM curves across BMI, GAM curves for pulse pressure and heart rate, and site-specific BMI slopes.

